# *In silico* analysis of the CXCL12/CXCR4/CXCR7 network identifies candidate gene-miRNA signatures associated with mesenchymal classification and prognosis in glioblastoma

**DOI:** 10.64898/2026.12.17.26370770

**Authors:** Thaynan Lopes Gonçalves, Gabriel Cardoso Machado, Valéria Pereira Ferrer

## Abstract

Glioblastoma (GBM) is the most aggressive primary brain tumor in adults and is characterized by high molecular heterogeneity and extensive tumor microenvironment remodeling. Although the CXCL12/CXCR4 axis contributes to GBM invasion, angiogenesis, stemness, and therapeutic resistance, whether it operates as part of a broader, subtype-specific transcriptional program remains unclear. We analyzed publicly-available transcriptomic and clinical GBM data to investigate CXCL12/CXCR4/CXCR7 pathway genes, highly co-expressed genes, and potential regulatory microRNAs (miRNAs) across classical, mesenchymal, neural, and proneural subtypes. Prognostic associations were assessed using Kaplan–Meier and Cox regression analyses, while subtype discrimination was evaluated by receiver operating characteristic (ROC) analysis and exploratory logistic regression followed by internal validation. Distinct subtype-specific transcriptional programs were identified, with mesenchymal tumors showing the highest expression of CXCL12, CXCR4, PIK3CD, PIK3CG, several co-expressed genes, and associated miRNAs. In multivariable Cox regression, PIK3R1 (HR = 0.80, 95% CI 0.67–0.96, *p* = 0.014) and miR-148a (HR = 1.50, 95% CI 1.09–2.07, *p* = 0.012) emerged as independent prognostic biomarkers, respectively associated with improved and poorer overall survival. Among protein-coding genes, C5AR1, NPC2, PIK3CG, PIK3CD, and CXCR4 showed the highest individual discriminatory performance for the mesenchymal subtype (AUC = 0.82–0.90, all *p* < 0.001). Both the four-component signature (C5AR1, CXCR4, NPC2, and miR-22) and the six-component signature incorporating miR-142-3p and miR-340 demonstrated robust performance after internal validation. These findings characterize mesenchymal GBM as a coordinated transcriptional program extending beyond the canonical CXCL12/CXCR4 axis and identify candidate prognostic biomarkers and molecular signatures for subtype stratification.

## 1. Introduction

Glioblastoma (GBM) is the most common and aggressive primary malignant tumor of the central nervous system in adults, accounting for approximately 50% of all malignant gliomas. Despite continuous advances in neurosurgical techniques, radiotherapy, chemotherapy, and molecular profiling, the median overall survival (OS) of patients remains approximately 15–18 months, while the 5-year survival rate is below 10% (Louis et al. 2021; Pouyan et al. 2025; Singh et al. 2025). This poor clinical outcome reflects the remarkable biological complexity of GBM, which is characterized by extensive intratumoral heterogeneity, diffuse infiltration into surrounding brain tissue, high cellular plasticity, genomic instability, and remodeling of the tumor microenvironment (Mansour et al. 2025; Wang et al. 2025; Nomura et al. 2025).

The current World Health Organization (WHO) classification integrates histopathological and molecular characteristics to define adult-type diffuse gliomas, incorporating biomarkers such as IDH mutation status, chromosome 7 gain/chromosome 10 loss (+7/-10), EGFR amplification, and TERT promoter mutations (Louis et al. 2021). These advances have substantially improved diagnostic precision and clinical stratification. Nevertheless, patients harboring tumors with similar molecular alterations frequently exhibit distinct biological behavior, therapeutic responses, and clinical outcomes, highlighting that the currently adopted molecular classification still does not fully capture the transcriptional diversity and functional heterogeneity of GBM (Ma et al. 2020; Dejaegher et al. 2021; Nomura et al. 2025). Consequently, transcriptome-based approaches have become increasingly important for identifying biologically meaningful molecular programs capable of improving tumor stratification and revealing novel therapeutic vulnerabilities (Ellrott et al. 2025).

A major milestone in understanding GBM heterogeneity was the molecular classification proposed by Verhaak et al. (2010), who identified four transcriptionally distinct subtypes (classical, mesenchymal, proneural, and neural) using integrated transcriptomic analyses from The Cancer Genome Atlas (TCGA) (Verhaak et al. 2010). These subtypes differ substantially regarding genomic alterations, signaling pathway activation, cellular composition, and clinical behavior. Classical tumors are predominantly characterized by EGFR amplification and activation of Notch and Sonic Hedgehog signaling pathways, whereas mesenchymal tumors frequently harbor NF1 alterations and display increased activation of inflammatory pathways, NF-κB signaling, epithelial-to-mesenchymal transition programs, angiogenesis, extracellular matrix remodeling, and immune cell infiltration (Verhaak et al. 2010; Kim et al. 2021; Leung et al. 2023). Conversely, proneural tumors are enriched in PDGFRA alterations and oligodendrocytic lineage markers, whereas the neural subtype, as originally defined, exhibits expression profiles resembling differentiated neuronal tissues (Verhaak et al. 2010; Di Cintio et al. 2020). Although these molecular subtypes have significantly advanced our understanding of GBM biology, accumulating evidence suggests that they represent dynamic transcriptional states rather than rigid biological entities, allowing tumors to transition between subtypes during disease progression or following therapeutic intervention (Prager et al. 2020; Varn et al. 2022).

Among the signaling pathways implicated in GBM progression, the CXCL12/CXCR4 signaling axis has emerged as an important regulator of tumor invasion, angiogenesis, stem-cell maintenance, and therapeutic resistance (Rao et al. 2012; Munson et al. 2013; Gatti et al. 2013; Goffart et al. 2017; Wang et al. 2020). Notably, CXCR4 expression has also been associated with proneural-to-mesenchymal transition in GBM, suggesting a potential relationship between CXCR4 signaling and the establishment of mesenchymal tumor states (Khan et al. 2023). Binding of the chemokine CXCL12 to its canonical receptor CXCR4 activates multiple downstream signaling cascades, including PI3K/AKT, MAPK/ERK, JAK/STAT, and NF-κB pathways, collectively promoting cell proliferation, migration, survival, metabolic adaptation, and maintenance of glioma stem-like cells (Groblewska et al. 2020; Wang et al. 2020; Singh et al. 2020a). Moreover, the atypical receptor CXCR7 (ACKR3) modulates CXCL12 bioavailability and signaling dynamics by functioning both as a scavenger receptor and as an independent signaling molecule, thereby further increasing the complexity of this chemokine network (Shi et al. 2020; Schafer et al. 2023).

To date, most available studies have evaluated isolated components of the CXCL12/CXCR4 signaling pathway, predominantly focusing on CXCR4 expression or selected downstream effectors (Gatti et al. 2013; Goffart et al. 2017; Khan et al. 2023). In parallel, advances in high-throughput transcriptomics and computational biology have enabled the integration of gene expression, regulatory networks, immune-cell composition, and clinical outcomes, providing a systems-level perspective of GBM biology that may reveal novel biomarkers for prognosis and molecular stratification (Ellrott et al. 2025; Nomura et al. 2025).

Components of the canonical PI3K/AKT cascade, highly co-expressed genes, and post-transcriptional regulators, particularly miRNAs, may collectively determine subtype-specific biological programs that cannot be captured by analyzing individual genes in isolation. Therefore, the present study aimed to perform an integrative transcriptomic characterization of the CXCL12/CXCR4 signaling network across GBM molecular subtypes. We sought to identify subtype-associated transcriptional programs, independent prognostic biomarkers, and candidate molecular signatures that may contribute to improved biological understanding and future precision oncology strategies in GBM by combining differential expression analyses, survival analyses, Cox proportional hazards regression, receiver operating characteristic (ROC) analyses, exploratory multivariable molecular signatures and internal validation. From a translational perspective, reducing the number of molecular targets may simplify laboratory implementation, decrease assay complexity and costs, and improve reproducibility.

## 2. Materials and Methods

### 2.1 Gene and miRNA expression analysis

Microarray-based transcriptomic data were retrieved from the Glioma BioDiscovery Portal (National Cancer Institute; https://glioma-biodp.nci.nih.gov). Only samples classified as glioblastoma were included in the analyses. A total of 197 GBM samples were available, including classical (n = 53), mesenchymal (n = 57), proneural (n = 56), and neural (n = 31) molecular subtypes. Normalized expression values (z-scores) were downloaded for subsequent statistical analyses.

The candidate genes were selected based on their participation in the canonical CXCL12/CXCR4/CXCR7 signaling pathway, downstream PI3K/AKT signaling, or their identification as highly co-expressed genes in subsequent network analyses. The evaluated genes included *CXCL12, CXCR4, CXCR7, AKT1, PIK3CA, PIK3CB, PIK3CD, PIK3CG, PIK3R1, ARHGAP24, C5AR1, GPR176, IGF1, NPC2,* and *ROR2*.

Putative regulatory miRNAs for the CXCL12/CXCR4/CXCR7 network were identified using the “predicted gene regulators” function of the Glioma BioDiscovery Portal. This module retrieves miRNAs computationally predicted to target the queried genes based on MicroCosm V5. miRNAs showing statistically significant differential expression among molecular subtypes were represented in Fig. 3 and Supplementary Table S1. For subtype-specific survival analyses, miRNAs showing statistically significant associations with overall survival in Kaplan–Meier analyses were represented in Figs. 5 and 6. Gene and miRNA expression levels were compared among the four molecular subtypes using GraphPad Prism version 10.2 (GraphPad Software, San Diego, CA, USA), with boxplots used for graphical representation. Normality was assessed using the D’Agostino–Pearson and Shapiro–Wilk tests. Depending on data distribution, comparisons among molecular subtypes were performed using one-way ANOVA followed by Tukey’s multiple-comparisons test or the Kruskal–Wallis test followed by Dunn’s multiple-comparisons test. Adjusted *p*-values from the corresponding post hoc multiple-comparisons tests were used for pairwise comparisons. Statistical significance was defined as *p* < 0.05.

**Table 1A.** Univariable and multivariable Cox regression analyses of candidate genes.

| **Variable** | **Univariable HR** | **Univariable 95% CI** | **Univariable p** | **Multivariable HR** | **Multivariable 95% CI** | **Multivariable p** |
|---|---|---|---|---|---|---|
| Age | — | — | — | 1.03 | 1.02, 1.04 | <0.001 |
| CXCL12 | 0.90 | 0.81–0.99 | 0.027 | 0.89 | 0.78, 1.01 | 0.060 |
| CXCR4 | 1.11 | 1.02–1.20 | 0.017 | 0.98 | 0.86, 1.12 | 0.7 |
| GPR176 | 0.76 | 0.60–0.96 | 0.022 | 0.90 | 0.70, 1.17 | 0.4 |
| NPC2 | 1.16 | 1.04–1.30 | 0.010 | 1.14 | 0.95, 1.38 | 0.2 |
| PIK3R1 | 0.79 | 0.68–0.92 | 0.002 | 0.80 | 0.67, 0.96 | 0.014 |
| Mesenchymal vs Classical | — | — | — | 0.86 | 0.51, 1.47 | 0.6 |
| Neural vs Classical | — | — | — | 0.95 | 0.55, 1.65 | 0.9 |
| Proneural vs Classical | — | — | — | 1.26 | 0.77, 2.06 | 0.4 |

**Note.** The multivariable model included age, molecular subtype, CXCL12, CXCR4, GPR176, NPC2 and PIK3R1. Classical was the reference subtype. This multivariable Cox model was performed in the complete, non-stratified cohort and is not directly comparable to the subtype-stratified Kaplan-Meier screening presented in Figs. 4-6, which used a different statistical approach

### 2.2 Co-expression analysis

Genes co-expressed with *CXCL12*, *CXCR4*, and *CXCR7* were identified using the cBioPortal platform (Cerami et al. 2012; Gao et al. 2013) and the TCGA PanCancer Atlas GBM dataset (*n* = 592) (Hoadley et al. 2018). Genes presenting Pearson correlation coefficients greater than 0.40 were considered positively co-expressed. For each query gene, the five strongest positively correlated genes were selected (Fig S1) for downstream expression analyses across the four GBM molecular subtypes. Gene co-expression patterns were evaluated through correlation analyses using scatterplots. Data distribution was first assessed using the D’Agostino–Pearson normality test, followed by Spearman’s rank correlation test (ρ) for non-normally distributed data, or Pearson’s correlation test when normality assumptions were met. Statistical tests were two-tailed, and statistical significance was set at *p* < 0.05.

### 2.3 Kaplan–Meier survival analysis

Kaplan–Meier survival analyses were performed for the evaluated candidate genes and miRNAs within each molecular subtype. Only markers showing statistically significant associations with overall survival are presented in Figs. 4–6. After data curation, a total of 182 patients were included in the survival analysis, distributed as classical (*n*=51); mesenchymal (*n*=56), proneural (*n*=52) and neural (*n*=23) subtypes. The reduced cohort size was attributable to missing vital status or survival time information for some patients. Patients were then dichotomized into high- and low-expression groups according to the median expression value within each molecular subtype. Survival distributions were compared using the log-rank (Mantel-Cox) test. These subtype-stratified Kaplan-Meier analyses represent a univariate screening step and are not directly comparable to the multivariable Cox regression analyses described below (Section 2.5), which were performed in the complete cohort, adjusted for age and molecular subtype as covariates rather than stratified by subtype. Because of these differences in cohort composition, covariate adjustment, and statistical approach, a gene or miRNA identified in the subtype-specific Kaplan-Meier screening is not expected to necessarily reach independent significance in the pooled multivariable Cox model, and vice-versa.

### 2.4 Statistical analysis

Statistical analyses were performed using GraphPad Prism version 10.2 and Jamovi 2.7.37. Continuous variables were initially evaluated for normality using the D’Agostino–Pearson and Shapiro–Wilk tests. Parametric or non-parametric statistical tests were selected accordingly. Where applicable, multiple comparisons were addressed using the corresponding post hoc multiple-comparisons tests. All statistical tests were two-tailed, and values of *p* < 0.05 were considered statistically significant.

### 2.5 Cox proportional hazards regression

To identify independent prognostic variables, Cox proportional hazards regression analyses were performed using Jamovi (version 2.7.37). Initially, univariable Cox regression was applied to evaluate the prognostic effect of candidate genes and candidate miRNAs individually. Molecular variables showing a statistically significant association with overall survival in univariable analysis (p < 0.05) were subsequently included in the corresponding multivariable Cox regression models. Age and molecular subtype were included as clinical covariates in both multivariable models. Hazard ratios (HRs), 95% confidence intervals (95% CIs), and Wald test p-values were reported for each variable.

### 2.6 Receiver operating characteristic analysis

Receiver operating characteristic (ROC) analyses were performed to evaluate the ability of individual genes and miRNAs to discriminate the mesenchymal subtype from the remaining GBM molecular subtypes. ROC curves were generated using the DiagROC module implemented in Jamovi. Classification performance was quantified by the area under the ROC curve (AUC), with corresponding 95% confidence intervals. The optimal cutoff was determined using Youden’s index. Sensitivity, specificity, positive predictive value, negative predictive value, and likelihood ratios were also calculated.

### 2.7 Logistic regression

Multivariable binary logistic regression models were constructed to investigate whether combinations of candidate biomarkers improved discrimination of the mesenchymal subtype. Candidate genes and miRNAs showing the best individual classification performance in ROC analyses were entered into multivariable models. Model fit was evaluated using the Akaike Information Criterion (AIC), model deviance, and McFadden’s pseudo-R². Regression coefficients, standard errors, Wald statistics, and associated *p*-values were reported. These models were considered exploratory and intended exclusively for hypothesis generation. Integrated mRNA–miRNA logistic regression models were fitted using complete-case analysis. Only patients with available expression values for all genes, miRNAs and the binary outcome were included.

### 2.8 Internal validation of discriminatory performance of the signatures

To assess model robustness and estimate potential overfitting, all molecular classifier signatures underwent internal validation using the complete-case discovery cohort. Only patients with complete data for all biomarkers included in the evaluated signatures were retained, resulting in a final cohort of 167 patients (54 mesenchymal and 113 non-mesenchymal tumors). To enable a direct and unbiased comparison across signatures, all four models were re-fitted and evaluated in this same complete-case cohort; thus, their apparent performance estimates may differ slightly from those obtained in the signature-specific datasets. Four logistic regression models were evaluated: (i) the three-gene signature (C5AR1, CXCR4 and NPC2), (ii) the three-miRNA signature (miR-22, miR-142-3p and miR-340), (iii) the four-marker signature (C5AR1, CXCR4, NPC2, and miR-22), and (iv) the complete integrated signature (C5AR1, CXCR4, NPC2, miR-22, miR-142-3p, and miR-340). Continuous predictors were standardized using z-score transformation within each training subset to avoid information leakage during model validation. Internal validation was performed using two complementary resampling approaches. First, optimism was estimated through 1,000 stratified bootstrap resamples, and optimism-corrected AUC values were calculated by subtracting the average optimism from the apparent performance. Second, repeated stratified 10-fold cross-validation with 20 repetitions (200 model fits) was performed to estimate cross-validated discrimination and prediction error. Model calibration was evaluated by calibration plots, calibration intercept and calibration slope. Predictive accuracy was quantified using the Brier score, whereas clinical utility was assessed through decision curve analysis across threshold probabilities ranging from 0.05 to 0.80.

## 3. Results

### 3.1 Differential expression of the CXCL12/CXCR4 signaling network across GBM molecular subtypes

To test whether the CXCL12/CXCR4 network operates as a coordinated, subtype-specific program, we first compared the expression profiles of canonical components of the CXCL12/CXCR4 signaling pathway and PI3K-related downstream genes among the four molecular subtypes of GBM (Fig. 1). CXCL12 expression differed significantly (*p* < 0.0001) among molecular subtypes, with the highest transcript levels observed in the mesenchymal subtype (median = 0.63) compared to classical (median = –1.29, *p* < 0.0001) and proneural (median = –0.46, *p* = 0.0071) tumors (Fig. 1A). Additionally, the classical subtype (median = – 1.29) presented lower transcription levels than both the proneural subtype (median = -0.46, *p* = 0.0013) and the neural cohort (median = -0.010, *p* = 0.0015). A similar expression pattern was observed for CXCR4, which showed its highest expression in mesenchymal GBM (median = 0.85; Fig 1B); comparatively higher than in the classical (median = 0.23, p = 0.0039), proneural (median = –0.95, p < 0.0001), and neural (median = 0.289, p = 0.0045) subtypes. In contrast, proneural tumors exhibited the lowest expression levels, while classical and neural tumors displayed intermediate values (Fig. 1B; *p* < 0.0001 for both pairwise comparisons). Conversely, CXCR7 exhibited relatively modest subtype-dependent variation (Fig. 1C). Specifically, CXCR7 expression in classical tumors (median = 0.39) was higher than in the mesenchymal subtype (median = –0.71, *p* = 0.0090), and mesenchymal tumors showed lower expression than neural subtype (median = 0.73, *p* = 0.0082).

**Fig. 1.**
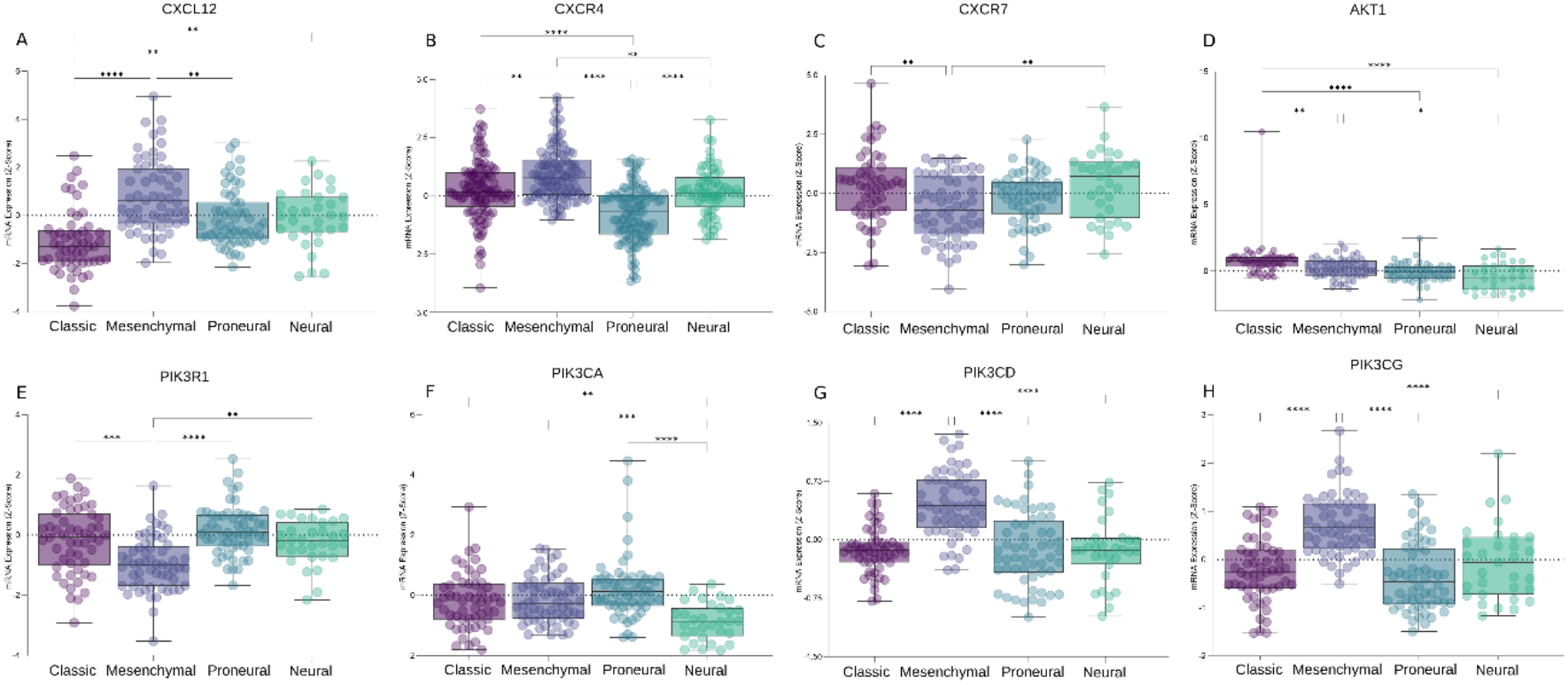
Differential expression of genes from the CXCL12/CXCR4/PI3K signaling network across GBM molecular subtypes. Normalized mRNA expression levels (z-scores) of CXCL12 (A), CXCR4 (B), CXCR7/ACKR3 (C), AKT1 (D), PIK3R1 (E), PIK3CA (F), PIK3CD (G), and PIK3CG (H) in the classical, mesenchymal, proneural, and neural GBM subtypes. Each point represents an individual tumor sample. Boxes indicate the interquartile range, horizontal lines denote the median, and whiskers represent the observed data range. Differences among molecular subtypes were assessed using one-way ANOVA followed by Tukey’s multiple-comparisons test or the Kruskal–Wallis test followed by Dunn’s multiple-comparisons test, according to data distribution. To improve readability, only statistically significant pairwise comparisons are displayed. Exact P values, statistical tests, and median values with interquartile ranges are provided in Supplementary Table S1. *p < 0.05, **p < 0.01, ***p < 0.001, and ****p < 0.0001.

Among downstream signaling molecules, AKT1 expression (Fig. 1D) in the classical subtype (median = 0.76) was higher when compared to mesenchymal (median = 0.177, *p* = 0.0036), proneural (median = -0.090, *p* < 0.0001), and neural cohorts (median = -0.478, *p* < 0.0001). Lastly, mesenchymal tumors exhibited higher AKT1 expression than the neural subtype (*p* = 0.0425). In contrast, significant subtype-dependent differences were observed for several PI3K family members. PIK3R1 expression (Fig. 1E) in the proneural subtype (median = 0.094) was higher than in mesenchymal samples (median = –0.98, *p* < 0.0001). Additionally, mesenchymal tumors also presented lower PIK3R1 levels than both classical (median = –0.07, p = 0.0001) and neural cohorts (median = -0.18, *p* = 0.0052). Distinct behavior was observed for PIK3CA (Fig. 1F), which showed significantly reduced expression in neural tumors (median = -0.860) compared with the remaining molecular subtypes: proneural (median = 0.12, p < 0.0001), classical (median = -0.21, p = 0.0027), and mesenchymal (median = -0.27, *p* = 0.0010). PIK3CD and PIK3CG presented subtype-dependent variation, with mesenchymal tumors displaying the highest transcript abundance. Pairwise comparisons confirmed that mesenchymal PIK3CD expression (median = 0.44, Fig. 1G) was higher than in the classical (median = -0.13, p < 0.0001), proneural (median = -0.16, *p*< 0.0001), and neural cohorts (median = -0.13, *p* < 0.0001). Similarly, mesenchymal PIK3CG expression (median = 0.66, Fig. 1H) was higher when compared to the classical (median = -0.26, p < 0.0001), proneural (median = -0.47, *p* < 0.0001), and neural subtypes (median = -0.06, *p* < 0.0001).

To improve figure readability, only statistically significant comparisons are displayed in Fig. 1. Detailed statistical information, including exact p values, and median (Q1–Q3) values for all molecular subtypes, is provided in the Supplementary Table S1.

Overall, these findings indicate that activation of the CXCL12/CXCR4 signaling network is not homogeneous across GBM molecular subtypes but is predominantly associated with the mesenchymal transcriptional phenotype, which consistently exhibited increased expression of multiple canonical pathway components and downstream signaling molecules.

### 3.2 Selected CXCL12/CXCR4/CXCR7 network-related genes are preferentially expressed in the mesenchymal GBM subtype

To expand the characterization of the CXCL12/CXCR4 signaling network, Pearson correlation analyses were performed to identify genes positively associated with *CXCL12*, *CXCR4*, and *CXCR7* expression (Supplementary Fig. S1). Moderate to strong positive correlations (r > 0.5) were observed between *CXCL12* and immunoglobulin superfamily containing leucine rich repeat protein (*ISLR*), Rho GTPase activating protein 24 (*ARHGAP24*), receptor tyrosine kinase-like orphan receptor 2 (*ROR2*), olfactomedin like 2B (*OLFML2B*) and insulin like growth factor 1 (*IGF1*) (Supplementary Fig. S1, A–E). Similarly, CXCR7 expression was positively correlated with solute carrier family 47 member 2 (*SLC47A2*), msh homeobox 1 (*MSX1*), limb and CNS expressed 1 (*LIX1*), transmembrane serine protease 7 (*TMPRSS7*) and Mannan binding lectin serine peptidase 1 (*MASP1*) (Supplementary Fig. S1, F–J). CXCR4 demonstrated significant positive correlations with G protein-coupled receptor 183 (*GPR183*), regulator of G protein signaling 1 (*RGS1*), *NPC* intracellular cholesterol transporter 2 (*NPC2*), complement C5a receptor 1 (*C5AR1*) and syntaxin 11 (*STX11*) (Supplementary Fig. S1, K–O).

The expression of six selected genes related to the CXCL12/CXCR4/CXCR7 signaling network was subsequently compared across GBM molecular subtypes (Fig. 2 and Supplementary Table S1), with all global comparisons reaching statistical significance (all *p* ≤ 0.0003). A consistent pattern emerged in which the mesenchymal subtype exhibited the highest transcriptional levels for all evaluated genes, including ARHGAP24 (median = 0.53, Fig 2A), C5AR1 (median = 1.28, Fig 2B), GPR176 (median = 0.18, Fig 2C), IGF1 (median = 0.44, Fig 2D), NPC2 (median = 1.36, Fig 2E), and ROR2 (median = 0.42, Fig 2F).

**Fig. 2.**
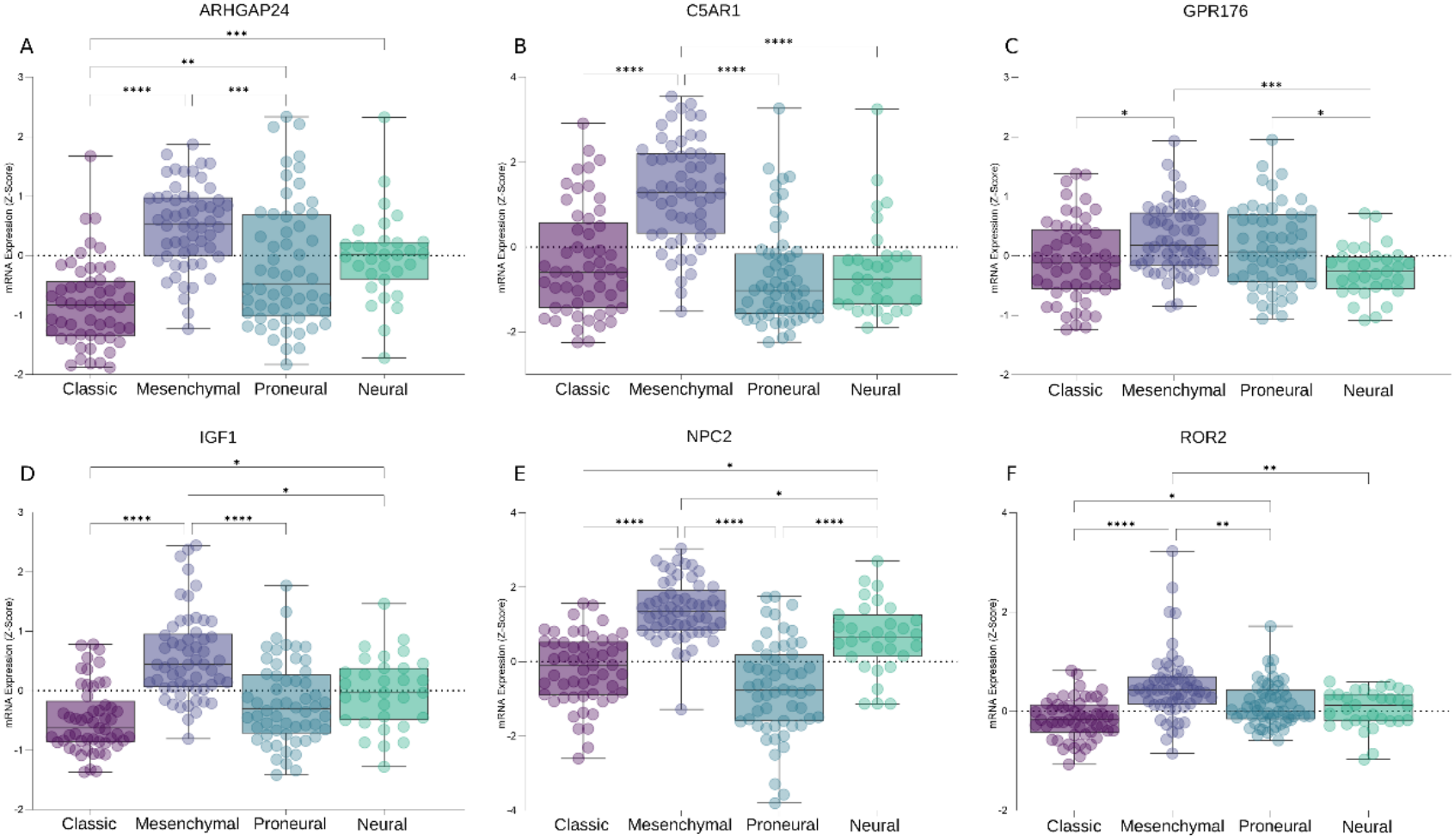
CXCL12/CXCR4/CXCR7 network-related genes are preferentially expressed in the mesenchymal GBM subtype. Normalized mRNA expression levels (z-scores) of ARHGAP24 (A), C5AR1 (B), GPR176 (C), IGF1 (D), NPC2 (E), and ROR2 (F) in classical, mesenchymal, proneural, and neural GBM subtypes. The selected genes were evaluated in relation to the CXCL12/CXCR4/CXCR7 signaling network. Each point represents an individual tumor sample. Boxes indicate the interquartile range, horizontal lines denote the median, and whiskers represent the observed data range. Differences among subtypes were evaluated using the Kruskal–Wallis test followed by Dunn’s multiple-comparisons test. Only statistically significant pairwise comparisons are shown. Exact P values, statistical tests, and median values with interquartile ranges are reported in Supplementary Table S1. *p < 0.05, **p < 0.01, ***p < 0.001, and ****p < 0.0001.

Pairwise comparisons confirmed that mesenchymal tumors consistently displayed higher expression than the classical subtype for all six genes: ARHGAP24 (median = -0.83, Fig 2A), C5AR1 (median = -1.590, Fig 2B), IGF1 (median = -0.63, Fig 2D), NPC2 (median = -0.09, Fig 2E) and ROR2 (median = -0.17, Fig 2F) all *p* < 0.0001; and GPR176 (median = -0.10, *p* = 0.0142, Fig 2C). The classical subtype generally exhibited the lowest expression levels. In comparison with the proneural subtype, mesenchymal tumors also exhibited significantly increased expression of ARHGAP24 (median = -0.471, *p* = 0.0002), C5AR1 (median = -1.02, *p* < 0.0001), IGF1 (median = -0.31, *p* < 0.0001) and NPC2 (median = -0.76, *p* < 0.0001), and ROR2 (median = 0.01, *p* = 0.0059), whereas no significant difference was observed for GPR176 (median = 0.07, *p* > 0.999). Relative to the neural subtype, mesenchymal tumors likewise showed significantly higher expression of ARHGAP24 (median = 0.07, *p* = 0.0228), C5AR1 (median = -0.767, *p* < 0.0001), GPR176 (median = -0.262, *p* = 0.0005), IGF1 (median = -0.034, *p* = 0.0154), NPC2 (median = 0.672, *p* = 0.0224), and ROR2 (median = 0.12, *p* = 0.0087). Therefore, the neural and proneural subtypes showed intermediate expression profiles depending on the gene analyzed.

Collectively, these findings demonstrate a coordinated upregulation of the CXCL12/CXCR4/CXCR7-associated transcriptional network in mesenchymal GBM, supporting the association of these selected genes with the aggressive mesenchymal phenotype.

### 3.3 Differential expression of putative regulatory miRNAs across GBM molecular subtypes

The expression patterns of candidate miRNAs for regulation of the CXCL12/CXCR4 network, according to the Glioma BioDiscovery Portal analysis, were subsequently evaluated across the four GBM molecular subtypes (Fig 3).

**Fig. 3.**
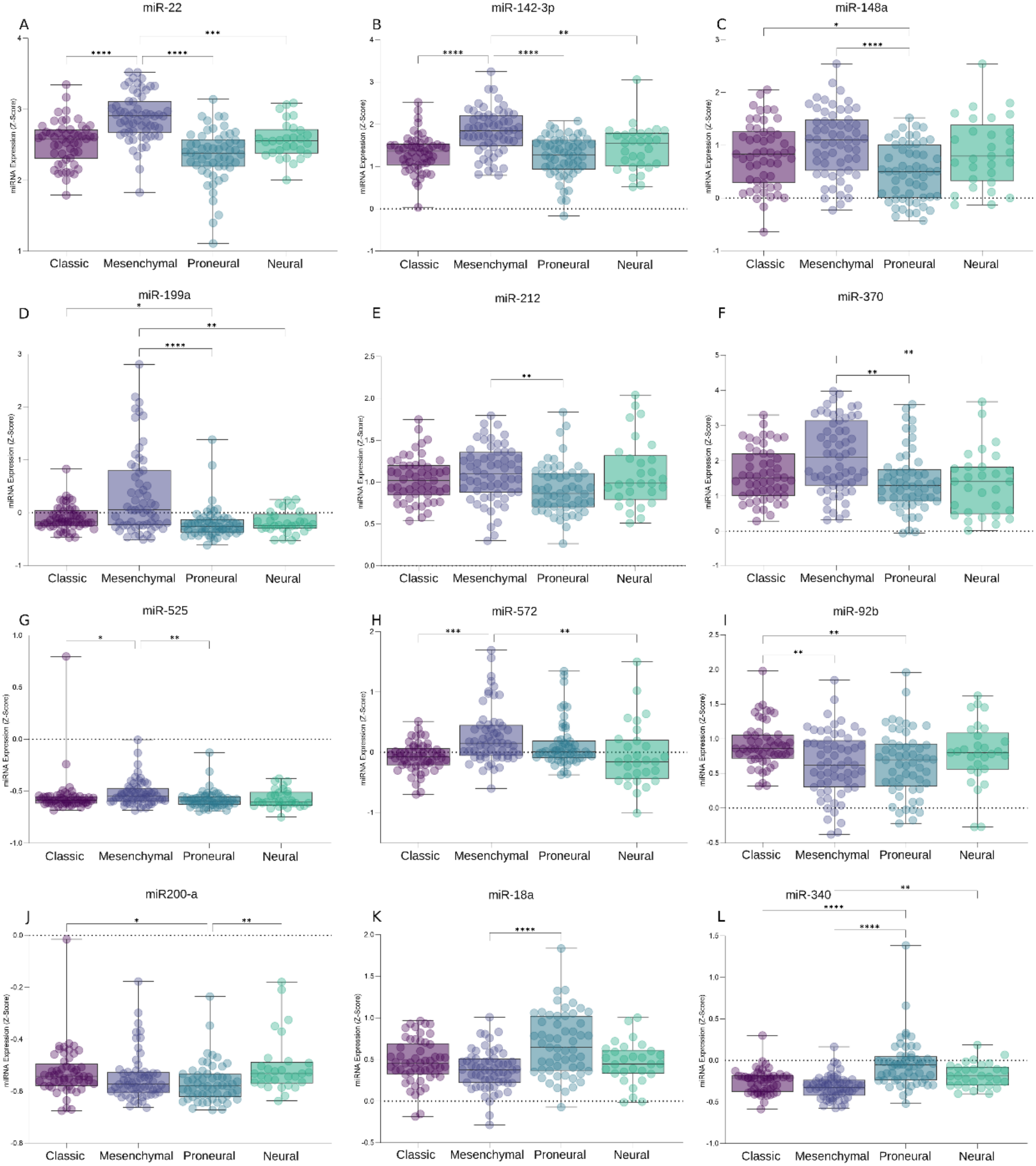
Differential expression of putative CXCL12/CXCR4 network-regulatory miRNAs across GBM molecular subtypes. Normalized expression levels of miR-22 (A), miR-142-3p (B), miR-148a (C), miR-199a-5p (D), miR-212 (E), miR-370 (F), miR-525 (G), miR-572 (H), miR-92b (I), miR-200a (J), miR-18a (K), and miR-340 (L) in the classical, mesenchymal, proneural, and neural GBM subtypes. Each point represents an individual tumor sample. Boxes indicate the interquartile range, horizontal lines denote the median, and whiskers represent the observed data range. Differences among molecular subtypes were assessed using one-way ANOVA followed by Tukey’s multiple-comparisons test or the Kruskal–Wallis test followed by Dunn’s multiple-comparisons test, according to data distribution. Only statistically significant pairwise comparisons are displayed. Exact P values, statistical tests, and median values with interquartile ranges are provided in Supplementary Table S1. *p < 0.05, **p < 0.01, ***p < 0.001, and ****p < 0.0001.

Several miRNAs exhibited marked subtype-dependent expression profiles. miR-22, miR-142-3p, miR-148a, miR-199a, miR-212, miR-370, miR-525, and miR-572 showed significantly increased expression in the mesenchymal subtype, whereas miR-18a and miR-340 demonstrated the opposite pattern, with reduced expression in mesenchymal tumors and increased expression in proneural GBM (Fig. 3).

Specifically, miR-22 reached its highest median expression in mesenchymal tumors (median = 2.905, Fig 3A), significantly exceeding the classical (median = 2.584, *p* = 0.0001), neural (median = 2.552, *p* = 0.0003), and proneural (median = 2.384, *p* < 0.0001) subtypes. Similarly, miR-142-3p (Fig 3B) showed its highest expression in the mesenchymal subtype (median = 1.845), compared with the classical (median = 1.364, *p* < 0.0001), neural (median = 1.556, *p* = 0.0026), and proneural (median = 1.282, *p* < 0.0001) subtypes. Mesenchymal tumors also displayed the highest median expression of miR-148a (median = 1.103, Fig 3C), which was significantly higher than the proneural subtype (median = 0.502, *p* < 0.0001); miR-199a-5p (median = 0.056, Fig 3D), which exceeded the neural (median = −0.238, *p* = 0.0082) and proneural (median −0.262, *p* < 0.0001) subtypes; miR-212 (median = 1.096, Fig 3E), which was higher than the proneural subtype (0.866, *p* = 0.0042); miR-370 (median = 2.113, Fig 3F), which was significantly higher than the neural (median = 1.41, *p* = 0.0047) and proneural (median = 1.292, *p* = 0.001) subtypes; miR-525 (median = −0.543, Fig 3G), which differed from the classical (median = −0.589, *p* = 0.0314) and proneural (median = −0.592, *p* = 0.0022) subtypes; and miR-572 (median = 0.151, Fig 3H), which was significantly higher than the classical (median = −0.074, *p* = 0.0001) and neural (median = −0.158, *p* = 0.0010) subtypes.

In contrast, the classical subtype exhibited the highest median expression of miR-92b (median = 0.857, Fig 3I), significantly higher than the mesenchymal (median = 0.62, *p* = 0.0076) and proneural (median = 0.696, *p* = 0.0089) subtypes. The classical subtype median expression of miR-200a was −0.542 (Fig 3J) and significant pairwise differences were observed only between the classical-proneural (median = −0.58, *p* = 0.0148) subtypes, and between the neural (median = −0.532) and proneural subtypes (*p* = 0.0055).

Finally, the proneural subtype exhibited the highest median expression of miR-18a (median = 0.645, Fig 3K), significantly exceeding the mesenchymal (median = 0.375, *p* < 0.0001) subtype. Likewise, miR-340 (Fig 3L) showed its highest median expression in the proneural subtype (median = −0.055), significantly higher than the classical (median = −0.211, *p* < 0.0001) and mesenchymal (median = −0.323, adjusted *p* < 0.0001) subtypes.

Overall, these findings indicate that the mesenchymal subtype concentrates the largest number of differentially overexpressed miRNAs, whereas the classical, neural, and proneural subtypes display subtype-specific enrichment for a smaller subset of microRNAs, highlighting distinct regulatory landscapes among GBM molecular subtypes.

### 3.4 Subtype-specific survival analyses reveal context-dependent prognostic associations of genes and miRNAs

To investigate the prognostic relevance of candidate genes from CXCL12/CXCR4 network, Kaplan–Meier survival analyses were performed for each molecular GBM subtype (Fig 4). Within the proneural subtype, elevated CXCR4 (p = 0.009, Fig 4A), PIK3CD (p = 0.043, Fig. 4B), NPC2 (p = 0.008, Fig 4C) and C5AR1 (p = 0.015, Fig 4D) expression was significantly associated with reduced overall survival (OS). In contrast, for PIK3CB (p = 0.031, Fig 4E), the elevated expression was associated with better prognosis.

**Fig. 4.**
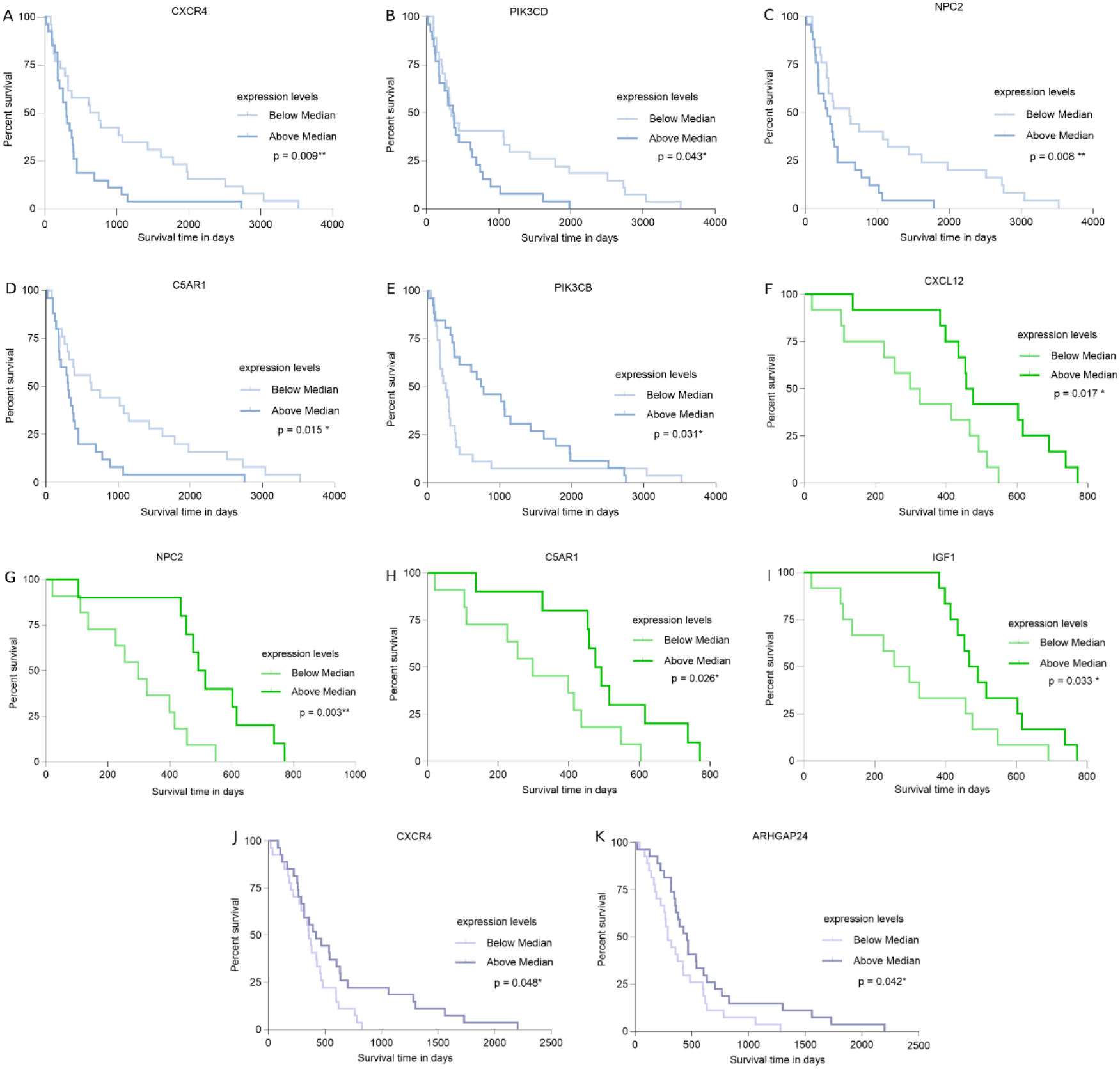
Subtype-specific associations between CXCL12/CXCR4 network-related gene expression and overall survival in GBM. Kaplan–Meier curves showing overall survival according to the expression of CXCL12/CXCR4 network-related genes within the proneural, neural, and mesenchymal GBM subtypes. Analyses in the proneural subtype comprised CXCR4 (A), PIK3CD (B), NPC2 (C), C5AR1 (D), and PIK3CB (E). Analyses in the neural subtype comprised CXCL12 (F), NPC2 (G), C5AR1 (H), and IGF1 (I). Analyses in the Mesenchymal subtype comprised CXCR4 (J) and ARHGAP24 (K). For each gene, patients were stratified into below-median and above-median expression groups using the median expression value within the corresponding molecular subtype. Survival time is presented in days, and the percentage of surviving patients is shown on the ordinate. Differences between survival curves were assessed using the two-sided log-rank (Mantel–Cox) test. Exact P values are displayed in the individual panels. Results from this univariate, subtype-stratified screening are exploratory and were not adjusted for multiple comparisons or clinical covariates; they should not be directly compared with the multivariable Cox regression analysis in the complete cohort (Table 1), which represents the primary confirmatory analysis of independent prognostic significance in this study.

In the neural subtype, elevated levels of CXCL12 (p = 0.017, Fig 4F), NPC2 (p = 0.003, Fig 4G), C5AR1 (p = 0.026, Fig 4H), and IGF1 (p = 0.033, Fig 4I) were significantly associated with better prognosis in this group.

Within the mesenchymal subtype, slightly significant survival associations were observed for CXCR4 (p = 0.048, Fig 4J) and ARHGAP24 (p = 0.042, Fig 4K), where patients exhibiting lower expression of these genes showed significantly poorer survival outcomes compared with those presenting higher transcript levels.

Overall, this Kaplan–Meier analysis demonstrated that the CXCL12/CXCR4 signaling network could influence prognosis in a subtype-dependent manner, with different pathway components contributing to patient outcome according to the underlying molecular context.

Kaplan–Meier analyses were subsequently performed to evaluate the prognostic significance of candidate miRNA biomarkers. The survival analyses identified subtype-specific prognostic miRNA signatures across the four molecular GBM subtypes (Fig 5 and Fig 6).

**Fig. 5.**
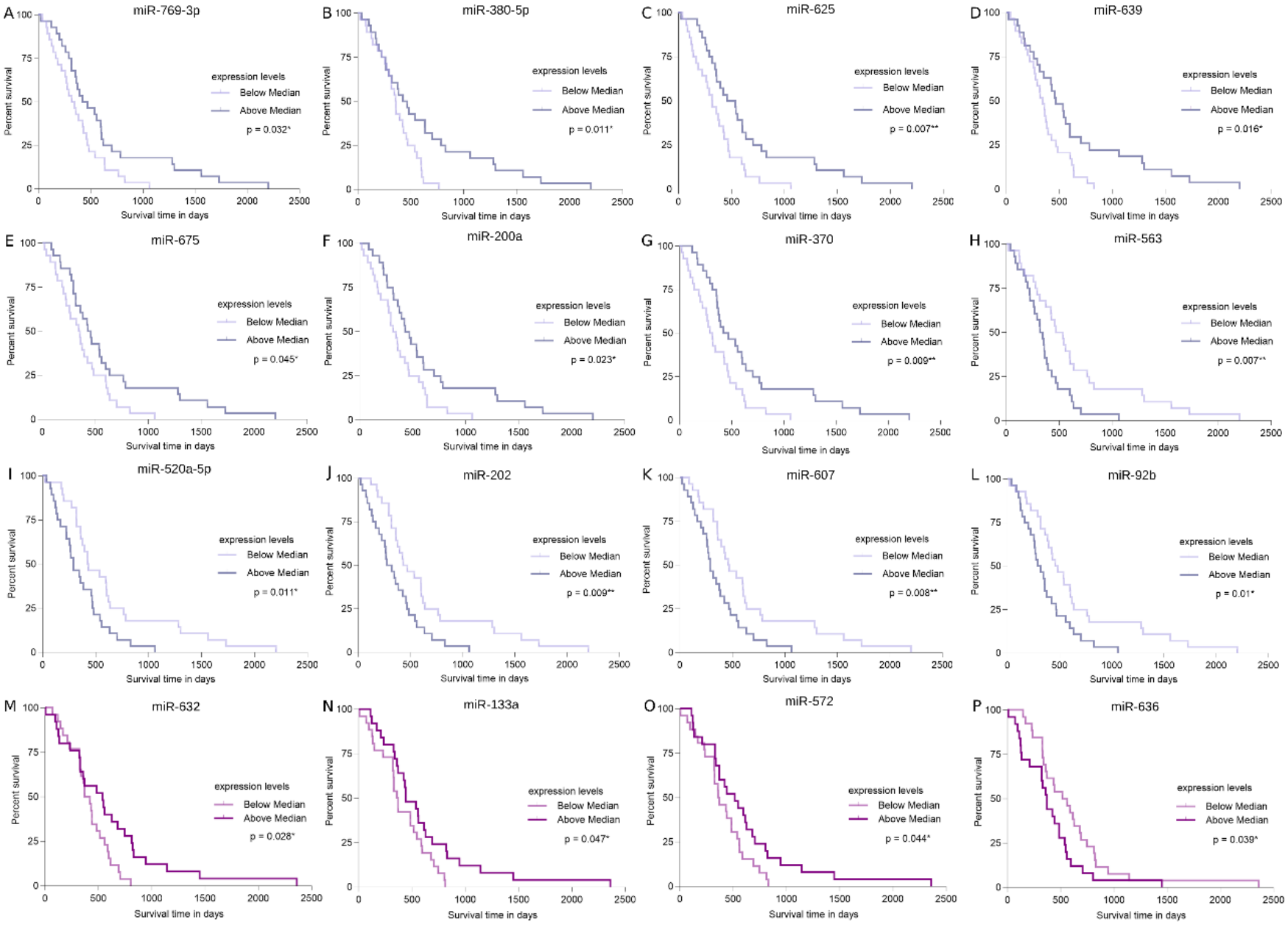
Prognostic associations of miRNA expression in mesenchymal and classical GBM subtypes. Kaplan–Meier curves showing OS according to miRNA expression within the mesenchymal and classical GBM subtypes. Analyses in the mesenchymal subtype comprised miR-769-3p (A), miR-380-5p (B), miR-625 (C), miR-639 (D), miR-675 (E), miR-200a (F), miR-370 (G), miR-563 (H), miR-520a-5p (I), miR-202 (J), miR-607 (K), and miR-92b (L). Analyses in the classical subtype comprise miR-632 (M), miR-133a (N), miR-572 (O), and miR-636 (P). For each miRNA, patients were classified into below-median and above-median expression groups using the median expression value within the corresponding molecular subtype. Survival time is shown in days, and the percentage of surviving patients is displayed on the ordinate. Differences between groups were evaluated using the two-sided log-rank (Mantel–Cox) test. Exact p values are indicated in each panel. Results from this univariate, subtype-stratified screening are exploratory and were not adjusted for multiple comparisons or clinical covariates; they should not be directly compared with the multivariable Cox regression analysis in the complete cohort (Table 1), which represents the primary confirmatory analysis of independent prognostic significance in this study.

**Fig. 6.**
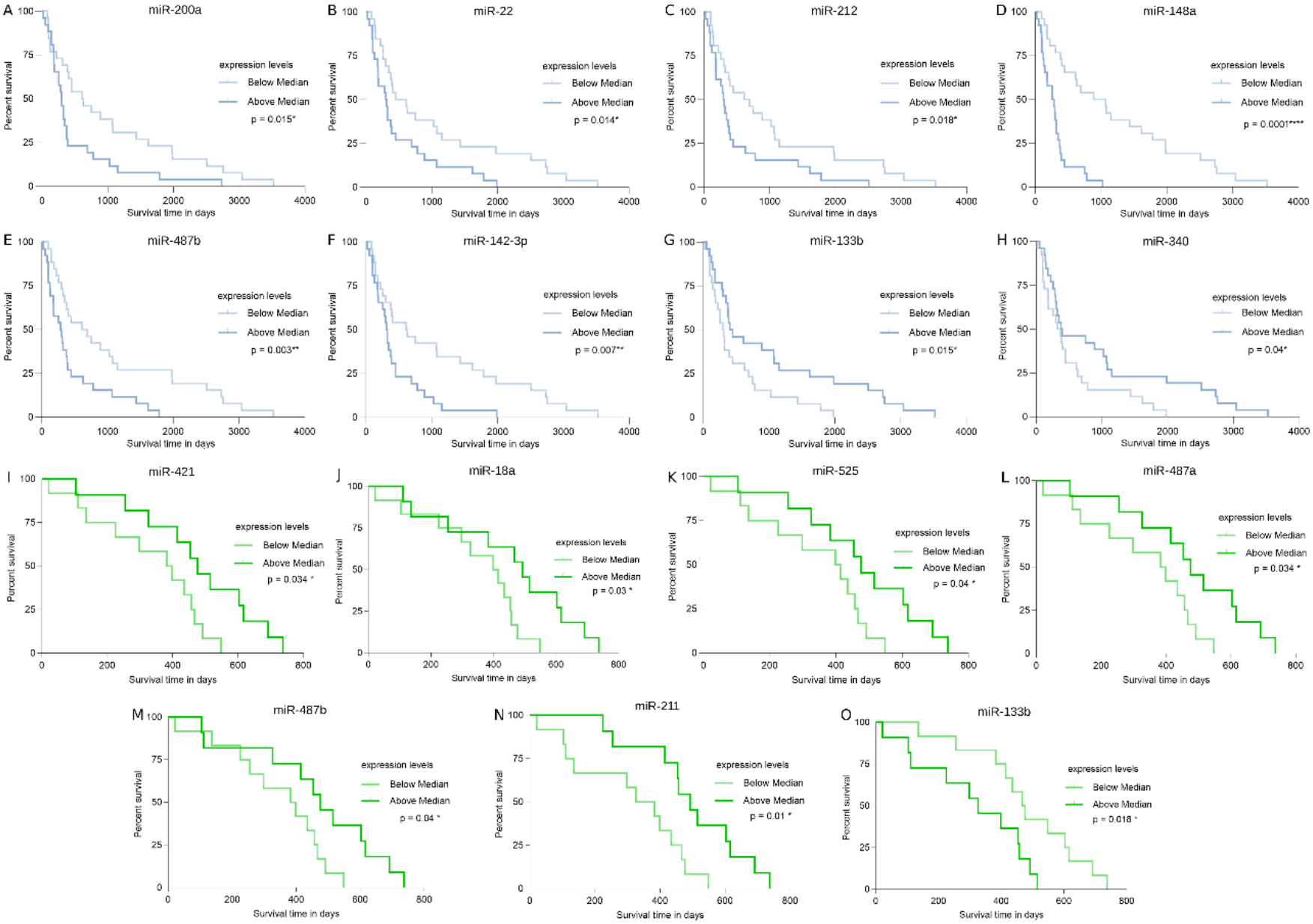
Prognostic associations of miRNA expression in proneural and neural GBM subtypes. Kaplan–Meier curves showing OS according to miRNA expression within the proneural and neural GBM subtypes. Analyses in the proneural subtype comprised miR-200a (A), miR-22 (B), miR-212 (C), miR-148a (D), miR-487b (E), miR-142-3p (F), miR-133b (G), and miR-340 (H). Analyses in the neural subtype comprise miR-421 (I), miR-18a (J), miR-525 (K), miR-487a (L), miR-487b (M), miR-211 (N), and miR-133b (O). For each miRNA, patients were stratified into below-median and above-median expression groups using the median expression value within the corresponding molecular subtype. Survival time is expressed in days, and the percentage of surviving patients is shown on the ordinate. Differences between survival curves were assessed using the two-sided log-rank (Mantel–Cox) test. Exact p values are displayed in the corresponding panels. Results from this univariate, subtype-stratified screening are exploratory and were not adjusted for multiple comparisons or clinical covariates; they should not be directly compared with the multivariable Cox regression analysis in the complete cohort (Table 1), which represents the primary confirmatory analysis of independent prognostic significance in this study.

The mesenchymal subtype exhibited the largest number of prognostic miRNAs, with higher expression of miR-769-3p (*p* = 0.032, Fig 5A), miR-380-5p (*p* = 0.011, Fig 5B), miR-625 (*p* = 0.007, Fig 5C), miR-639 (*p* = 0.016, Fig 5D), miR-675 (*p* = 0.045, Fig 5E), miR-200a (*p* = 0.023, Fig 5F) and miR-370 (*p* = 0.009, Fig 5G), all of which were significantly associated with increased OS. While higher expression of miR-563 (*p* = 0.007, Fig 5H), miR-520a-5p (*p* = 0.011, Fig 5I), miR-202 (*p* = 0.009, Fig 5J), miR-607 (*p* = 0.008, Fig 5K) and miR-92b (*p* = 0.009, Fig 5L) were all associated with reduced OS. In the classical subtype, elevated expression of miR-632 (*p* = 0.028, Fig 5M), miR-133a (*p* = 0.047, Fig 5N), and miR-572 (*p* = 0.044, Fig 5O) was associated with better OS, while higher expression of miR-636 (*p* = 0.039, Fig 5P) was associated with poorer survival.

The proneural subtype displayed a distinct prognostic profile, in which increased expression of miR-200a (*p* = 0.015, Fig 6A), miR-22 (*p* = 0.014, Fig 6B), miR-212 (*p* = 0.018, Fig 6C), miR-148a (*p* < 0.0001, Fig 6D), miR-487b (*p* = 0.003, Fig 6E) and miR-142-3p (*p* = 0.007, Fig 6F), significantly predicted worse survival outcomes. In turn, higher expression of miR-133b (*p* = 0.015, Fig 6G) and miR-340 (p = 0.04, Fig 6H) significantly predicted poor OS. Similarly, in the neural subtype, higher expression of miR-421 (*p* = 0.034, Fig 6I), miR-18a (*p* = 0.030, Fig 6J), miR-525 (*p* = 0.040, Fig 6K), miR-487a (*p* = 0.034, Fig 6L), miR-487b (*p* = 0.040, Fig 6M) and miR-211 (*p* = 0.018, Fig 6N) was significantly associated with better OS. miR-133b (p = 0.010, Fig 6O) was the only miRNA whose increasing expression significantly predicted worse OS in this subtype.

Collectively, these findings demonstrate that prognostic miRNA associations are highly subtype-dependent, with the mesenchymal subtype harboring the greatest number of CXCL12/CXCR4 putative regulatory miRNAs associated with OS. Noteworthy that these univariate, subtype-stratified analyses are methodologically distinct from the multivariable Cox regression analyses presented in Section 3.5, which evaluated candidate biomarkers in the complete cohort while adjusting for molecular subtype and age. Therefore, they are not directly comparable.

### 3.5 Cox proportional hazards regression identifies independent prognostic biomarkers

To determine whether the prognostic associations observed in Kaplan–Meier analyses remained significant after adjustment, univariable and multivariable Cox proportional hazards regression analyses were performed.

Among the evaluated genes, PIK3R1 (HR = 0.80, multivariable 95% CI = 0.67, 0.96, p = 0.014) was the only candidate retaining statistical significance, whereas CXCL12, CXCR4, NPC2 and GPR176 were not independently associated with survival after Cox multivariable modeling (Table 1A). Among the evaluated microRNAs, miR-148a (HR = 1.50, multivariable 95% CI = 1.09, 2.07, p = 0.012) emerged as the only independently significant prognostic biomarker (Table 1B).

**Table 1B.** Univariable and multivariable Cox regression analyses of candidate miRNAs.

| **Variable** | **Univariable HR** | **Univariable 95% CI** | **Univariable p** | **Multivariable HR** | **Multivariable 95% CI** | **Multivariable p** |
|---|---|---|---|---|---|---|
| Age | — | — | — | 1.03 | 1.01, 1.04 | <0.001 |
| miR-142-3p | 1.35 | 1.06–1.72 | 0.014 | 1.25 | 0.90, 1.74 | 0.2 |
| miR-148a | 1.75 | 1.36–2.23 | <0.001 | 1.50 | 1.09, 2.07 | 0.012 |
| miR-18a | 0.56 | 0.36–0.87 | 0.009 | 0.84 | 0.48, 1.48 | 0.5 |
| miR-22 | 1.63 | 1.16–2.31 | 0.005 | 1.05 | 0.63, 1.76 | 0.9 |
| miR-340 | 0.43 | 0.20–0.92 | 0.031 | 0.39 | 0.12, 1.29 | 0.12 |
| miR-487a | 1.78 | 1.04–3.06 | 0.036 | 1.54 | 0.60, 3.94 | 0.4 |
| miR-487b | 1.60 | 1.10–2.31 | 0.014 | 1.01 | 0.51, 1.99 | >0.9 |
| Mesenchymal vs Classical | — | — | — | 0.77 | 0.49, 1.21 | 0.3 |
| Neural vs Classical | — | — | — | 0.95 | 0.56, 1.64 | 0.9 |
| Proneural vs Classical | — | — | — | 1.48 | 0.88, 2.47 | 0.14 |

**Note.** The multivariable model included age, molecular subtype and the displayed miRNAs. Classical was the reference subtype. This multivariable Cox model was performed in the complete, non-stratified cohort and is not directly comparable to the subtype-stratified Kaplan-Meier screening presented in Figs. 4-6, which used a different statistical approach

Therefore, multivariable Cox regression confirmed age, PIK3R1, and miR-148a as independent prognostic variables, supporting their potential clinical relevance beyond simple differential expression analyses (Table 1A and 1B).

### 3.6 Gene, miRNA, and integrated molecular signatures discriminate the mesenchymal GBM subtype with high accuracy

Receiver operating characteristic analyses were performed to evaluate the ability of the candidate biomarkers to distinguish the mesenchymal subtype from the remaining GBM molecular subtypes (Table 2).

**Table 2.** Molecular classifier performance of individual potential biomarkers for identification of the mesenchymal subtype.

| **Biomarker** | **AUC** | **Mesenchymal-associated expression** | **95% CI** | **P** |
|---|---|---|---|---|
| C5AR1 | 0.898 | High | 0.853–0.943 | < 0.001 |
| NPC2 | 0.877 | High | 0.827–0.926 | < 0.001 |
| PIK3CG | 0.846 | High | 0.793–0.899 | < 0.001 |
| PIK3CD | 0.840 | High | 0.779–0.900 | < 0.001 |
| CXCR4 | 0.824 | High | 0.766–0.883 | < 0.001 |
| IGF1 | 0.806 | High | 0.745–0.868 | < 0.001 |
| ARHGAP24 | 0.787 | High | 0.721–0.852 | < 0.001 |
| PIK3R1 | 0.765 | Low | 0.692–0.838 | < 0.001 |
| miR-22 | 0.828 | High | 0.764–0.893 | < 0.001 |
| miR-142-3p | 0.774 | High | 0.698–0.849 | < 0.001 |
| miR-340 | 0.751 | Low | 0.680–0.823 | < 0.001 |
| miR-199a-5p | 0.695 | High | 0.605–0.785 | < 0.001 |
| miR-370 | 0.680 | High | 0.595–0.764 | < 0.001 |
| miR-572 | 0.679 | High | 0.598–0.760 | < 0.001 |
| miR-525 | 0.671 | High | 0.586–0.756 | < 0.001 |

Among protein-coding genes, C5AR1 demonstrated the highest classification performance (AUC = 0.898), followed by NPC2 (AUC = 0.877), PIK3CG (AUC = 0.846), PIK3CD (AUC = 0.840), CXCR4 (AUC = 0.824), IGF1 (AUC = 0.806), ARHGAP24 (AUC = 0.787), and PIK3R1 (AUC = 0.765). All these biomarkers significantly discriminated mesenchymal tumors (p < 0.001) from the remaining molecular subtypes.

Among miRNAs, miR-22 exhibited the highest discriminatory performance (AUC = 0.828), followed by miR-142-3p (AUC = 0.774), miR-340 (AUC = 0.751), miR-199a-5p (AUC = 0.695), miR-572 (AUC = 0.679), miR-370 (AUC = 0.680), and miR-525 (AUC = 0.671), all demonstrating statistically significant (p < 0.001) classification performance.

To investigate whether combinations of biomarkers improved discrimination of the mesenchymal molecular subtype, exploratory binary logistic regression models were constructed using gene-based, miRNA-based, and integrated molecular signatures (Table 3). Overall, combining multiple biomarkers consistently improved model performance compared with individual markers, demonstrating greater discriminatory accuracy and better overall model fit.

**Table 3.** Performance of the principal gene, miRNA and integrated logistic regression signatures.

| **Model** | **Molecular signature** | **AUC** | **McFadden R<sup>2</sup>** | **AIC** | **N** |
|---|---|---|---|---|---|
| Three-gene signature | C5AR1 + CXCR4 + NPC2 | 0.929 | 0.497 | 115.3 | 171 |
| Three-miRNA signature | miR-22 + miR-142-3p + miR-340 | 0.906 | 0.419 | 147.4 | 196 |
| Four-component signature | C5AR1 + CXCR4 + NPC2 + miR-22 | 0.950 | 0.576 | 99.2 | 167 |
| Six-component signature | C5AR1 + CXCR4 + NPC2 + miR-22 + miR-142-3p + miR-340 | 0.960 | 0.613 | 95.4 | 167 |

**Note.** Higher AUC and McFadden R<sup>2</sup> and lower AIC indicate better apparent model performance. Apparent model performance was calculated using the maximum available sample size for each signature. For direct comparison and internal validation in a common complete-case cohort, see Table 4.

Among gene-based models, the three-gene signature composed of C5AR1, CXCR4, and NPC2 achieved excellent discriminatory performance, with an AUC of 0.929, a McFadden’s pseudo-*R*² of 0.497, and an AIC of 115.3 (N = 171). These results indicate that the model provided a strong fit to the data (McFadden’s pseudo-R² = 0.497) while maintaining excellent discrimination between mesenchymal and non-mesenchymal tumors.

The three-miRNA signature comprising miR-22, miR-142-3p, and miR-340 also demonstrated excellent predictive performance (AUC = 0.906), although with a lower model fit than the gene-based signature (McFadden’s pseudo-*R*² = 0.419; AIC = 147.4; N = 196), indicating that the transcriptomic signature alone provided slightly lower discriminatory performance than the gene-based signature.

Integration of gene and miRNA biomarkers further improved classification performance. The four-component signature, consisting of C5AR1, CXCR4, NPC2, and miR-22, increased the AUC to 0.950 while simultaneously improving model fit (McFadden’s pseudo-*R*² = 0.576) and reducing the AIC (reflecting a better balance between model quality and complexity) to 99.2 (N = 167). Addition of miR-142-3p and miR-340 generated the complete signature, which achieved the best overall performance among all evaluated models, with an AUC of 0.960, a McFadden’s pseudo-*R*² of 0.613, and the lowest AIC (95.4; N = 167).

Collectively, these findings demonstrate that, although both gene- and miRNA-based signatures individually exhibited excellent discriminatory capacity, integration of both molecular layers produced the highest predictive accuracy, reflecting a progressive improvement in mesenchymal discriminatory model performance.

### 3.7 Internal validation supports the robustness of the proposed molecular signatures

Internal validation was conducted after re-fitting all four signatures in the common complete-case cohort of 167 tumors, thereby enabling direct comparison across models (Table 4). Consequently, the apparent AUCs in Table 4 differ slightly from the signature-specific estimates reported in Table 3.

**Table 4.** Internal validation of the principal mesenchymal-subtype classifiers.

| **Signature** | **Apparent AUC** | **Mean optimism** | **Bootstrap-corrected AUC** | **Corrected AUC 95% CI** | **Mean CV AUC** | **CV AUC 95% interval** | **Mean CV Brier Score** | **Calibration intercept** | **Calibration slope** |
|---|---|---|---|---|---|---|---|---|---|
| 3 genes | 0.931498 | 0.005078 | 0.926420 | 0.893142–0.964290 | 0.922026 | 0.915606–0.926426 | 0.106280 | -0.027358 | 0.912150 |
| 3 miRNAs | 0.915765 | 0.010095 | 0.905671 | 0.867080–0.950512 | 0.901114 | 0.894043–0.908665 | 0.116547 | -0.061793 | 0.872505 |
| Four-component signature | 0.950180 | 0.006085 | 0.944096 | 0.915761–0.976082 | 0.937258 | 0.928880–0.942371 | 0.092804 | -0.027405 | 0.883601 |
| Six-component signature | 0.959521 | 0.011129 | 0.948392 | 0.920510–0.977876 | 0.941855 | 0.935943–0.946108 | 0.094993 | -0.012057 | 0.817388 |

**Note.** All models were re-estimated in the common complete-case cohort (n = 167); therefore, apparent AUCs may differ slightly from Table 3. Bootstrap used 1,000 stratified resamples. Repeated stratified 10-fold cross-validation used 20 repetitions. CV = cross-validated

Across all models, bootstrap resampling revealed low estimated optimism (0.005–0.011). Accordingly, discriminatory performance remained consistently high after optimism correction, with bootstrap-corrected AUCs of 0.906 for the three-miRNA signature, 0.926 for the three-gene signature, 0.944 for the four-component signature, and 0.948 for the complete integrated signature (Table 4). Notably, the integrated signatures preserved excellent discrimination after correction.

Repeated stratified 10-fold cross-validation further supported the stability of the models (Table 4), yielding mean AUCs of 0.901, 0.922, 0.937, and 0.942 for the three-miRNA, three-gene, four-component, and complete signatures, respectively, closely matching the bootstrap-corrected estimates.

Calibration remained satisfactory across all models (Table 4), with intercepts close to zero (−0.062 to −0.012) and slopes ranging from 0.817 to 0.912. Prediction errors were also low (mean cross-validated Brier scores, 0.093–0.117), with the four-component signature achieving the lowest Brier score (0.093), followed closely by the complete signature (0.095).

Decision curve analysis showed positive net benefit across a broad range of threshold probabilities, with the integrated signatures generally providing greater net benefit than the gene- or miRNA-only models. Together, these findings indicate that the high discriminatory performance of the integrated signatures was maintained across complementary internal validation approaches, with the four-component model achieving performance comparable to the more complex complete signature.

### 3.8 The parsimonious three-gene signature performs comparably to more complex integrated models

Pairwise comparisons of ROC curves were performed using DeLong’s test to determine whether integration of additional biomarkers significantly improved the discriminatory performance of the proposed molecular signatures (Table 5). Although the integrated signatures consistently achieved higher AUC values than the individual gene- or miRNA-based models, most pairwise differences were modest and did not reach statistical significance after correction for multiple comparisons (Table 5).

**Table 5.** Pairwise comparison of the principal classifiers using the DeLong test.

| **Comparison** | **AUC 1** | **AUC 2** | **ΔAUC (1−2)** | **95% CI for ΔAUC** | **z** | **p (DeLong)** | **Holm-adjusted p** |
|---|---|---|---|---|---|---|---|
| 3 genes vs 3 miRNAs | 0.931 | 0.916 | 0.016 | −0.034 to 0.066 | 0.617 | 0.537 | 0.537 |
| 3 genes vs four components signature | 0.931 | 0.950 | −0.019 | −0.039 to 0.002 | −1.797 | 0.072 | 0.217 |
| Four components signature vs complete signature | 0.950 | 0.960 | −0.009 | −0.025 to 0.006 | −1.190 | 0.234 | 0.468 |
| 3 genes vs complete signature | 0.931 | 0.960 | −0.028 | −0.051 to −0.005 | −2.374 | 0.018 | 0.070 |

**Note.** Holm correction was applied across the four prespecified comparisons.

No significant difference was observed between the three-gene and three-miRNA signatures (AUC = 0.931 vs. 0.916; ΔAUC = 0.016, 95% CI −0.034 to 0.066; *p* = 0.537), indicating comparable discriminatory performance between both molecular approaches. Likewise, incorporation of miR-22 into the three-gene model (four components signatures) increased the AUC from 0.931 to 0.950 (ΔAUC = −0.019, 95% CI −0.039 to 0.002), although this improvement did not reach statistical significance (*p* = 0.072; Holm-adjusted *p* = 0.217).

Similarly, expansion to the integrated complete signature produced only a modest increase in discrimination (AUC = 0.950 vs. 0.960; ΔAUC = −0.009, 95% CI −0.025 to 0.006), with no significant difference between both integrated models (*p* = 0.234; Holm-adjusted *p* = 0.468).

The largest improvement in discrimination was observed when the complete signature was compared with the three-gene model, increasing the AUC from 0.931 to 0.960 (ΔAUC = −0.028, 95% CI −0.051 to −0.005). This difference reached nominal statistical significance according to DeLong’s test (*p* = 0.018); however, statistical significance was not maintained after Holm correction for multiple comparisons (adjusted *p* = 0.070).

Taken together, integration of miRNA biomarkers resulted in incremental numerical improvements in discrimination, with the highest AUC observed for the complete integrated signature. However, none of the pairwise differences remained statistically significant after correction for multiple comparisons. Given its excellent discriminatory performance using only three biomarkers, the three-gene signature therefore represents the most parsimonious model evaluated, while the integrated signatures provide evidence of potential incremental value from incorporating miRNA information.

## 4. Discussion

GBM remains one of the most biologically heterogeneous human malignancies, and this complexity continues to limit the development of effective targeted therapies despite substantial advances in molecular classification (Verhaak et al. 2010; Louis et al. 2021). While the CXCL12/CXCR4 signaling axis has long been recognized as an important regulator of glioma invasion, angiogenesis, stem-cell maintenance, and therapeutic resistance (Singh et al. 2020b; Shi et al. 2020; Codrici et al. 2022), most previous investigations have focused on isolated pathway components. In contrast, the present study adopted an integrative transcriptomic approach encompassing canonical pathway genes, highly correlated transcripts, regulatory miRNAs, prognostic analyses, classification performance, and exploratory molecular signatures.

Despite the consolidation of the molecular subtypes proposed by Verhaak as cornerstones for understanding GBM heterogeneity, the dynamic transition between these states and the molecular mechanisms underlying their distinct biological behavior remain incompletely understood (Verhaak et al. 2010; Prager et al. 2020; Varn et al. 2022). Our findings demonstrate that even the canonical components of the CXCL12/CXCR4 signaling pathway exhibit marked subtype-specific transcriptional patterns across the four GBM molecular subtypes. Rather than a uniform activation of the pathway, distinct molecular contexts were characterized by preferential expression of different canonical signaling components. Mesenchymal tumors preferentially expressed CXCL12, CXCR4, PIK3CD, and PIK3CG, whereas the classical subtype exhibited increased AKT1 and CXCR7 expression, and proneural tumors showed enrichment of PIK3CA and PIK3R1. These findings indicate that subtype-specific heterogeneity encompasses the canonical signaling machinery itself.

Additionally, the correlation analyses demonstrated remarkably strong positive associations between CXCR4 and several genes that have not traditionally been considered central components of this signaling pathway, suggesting that these genes may participate in a coordinated regulatory program rather than functioning independently. One of the most relevant observations was the consistent enrichment of multiple components of the CXCL12/CXCR4 signaling network within mesenchymal tumors. In addition to increased expression of CXCL12 and CXCR4, mesenchymal GBMs also exhibited elevated expression of PIK3CD, PIK3CG, ARHGAP24, C5AR1, GPR176, IGF1, NPC2, and ROR2. This systems-level organization extends the current understanding of chemokine signaling in GBM and suggests that downstream biological responses may depend on coordinated activation of multiple molecular modules rather than isolated receptor overexpression. This coordinated expression profile is highly consistent with the molecular characteristics originally described for the mesenchymal subtype, including activation of inflammatory pathways, extracellular matrix remodeling, enhanced angiogenesis, and increased infiltration by myeloid cells (Mansour et al. 2025; Pouyan et al. 2025).

Among the co-expressed genes, C5AR1 deserves particular attention. C5AR1 encodes the receptor for the complement anaphylatoxin C5a, a major mediator of inflammatory signaling and myeloid-cell recruitment (Kolev and Markiewski 2018). Increasing evidence indicates that C5a/C5aR1 signaling contributes to tumor progression by promoting chronic inflammation, immunosuppressive microenvironmental remodeling, angiogenesis, and metastatic behavior across several solid tumors (Ajona et al. 2019; Zheng et al. 2026). Importantly, recent studies have provided direct evidence for a functional role of C5aR1 in GBM, linking its increased expression to tumor progression, stemness, tumor microenvironment remodeling, and unfavorable patient outcomes (Meng et al. 2024; Oh et al. 2025). Our observation that C5AR1 exhibited the highest discriminatory performance for identification of the mesenchymal subtype (AUC = 0.898) extends these findings by suggesting that C5AR1 may also characterize the mesenchymal molecular state of GBM. Although functional validation is required, these results support C5AR1 as a candidate biomarker linking complement signaling to mesenchymal GBM biology.

Similarly, NPC2 emerged as one of the most informative genes identified in this study. NPC2 is classically recognized for its role in intracellular cholesterol trafficking and lysosomal cholesterol homeostasis (Storch and Xu 2009; Meng et al. 2020). Increasing evidence indicates that lipid metabolic reprogramming contributes to GBM progression and therapeutic resistance and interacts extensively with oncogenic signaling networks (Kao et al. 2023; Lu et al. 2025; Zarzuela et al. 2025). Notably, NPC2 has previously been identified as a potential biomarker in GBM, with altered expression associated with tumor characteristics and patient prognosis (Wei et al. 2021). Our finding of a strong correlation between NPC2 and CXCR4, together with its excellent ability to discriminate mesenchymal tumors (AUC = 0.877), extends these observations by linking NPC2 to the mesenchymal molecular state of GBM. This association raises the possibility that alterations in cholesterol trafficking and metabolic reprogramming may intersect with chemokine-mediated signaling in mesenchymal GBM, although functional studies will be required to establish such a mechanistic relationship.

Collectively, our findings demonstrate that the CXCL12/CXCR4 signaling network constitutes a coordinated transcriptional program preferentially associated with the mesenchymal subtype rather than a single dysregulated signaling pathway.

Another important finding was the identification of subtype-specific miRNA expression profiles associated with the CXCL12/CXCR4 signaling network. Among the evaluated molecules, miR-370, miR-572, miR-22, miR-142-3p, and miR-148a were preferentially expressed in mesenchymal tumors. miRNAs can simultaneously regulate multiple target genes and therefore act as important modulators of complex gene regulatory networks (Gurtan and Sharp 2013). Rather than functioning solely as isolated biomarkers, these miRNAs may participate in broader regulatory networks governing tumor-cell migration, inflammatory signaling, and tumor–immune interactions, processes previously linked to miR-22 and miR-142-3p in glioma and GBM models (Xu et al. 2014; Chen et al. 2016; Tu et al. 2022; Wei et al. 2025). The observation that the combined miRNA signature demonstrated better discriminatory performance than individual markers further supports the concept that integrated regulatory networks may more accurately reflect GBM molecular heterogeneity than single-marker analyses.

The survival analyses provided additional evidence supporting the biological relevance of the identified biomarkers. Although Kaplan–Meier analyses suggested prognostic associations for several candidate genes and miRNAs, multivariable Cox regression demonstrated that only a limited subset retained independent prognostic significance. Among protein-coding genes, PIK3R1 emerged as the only independent prognostic biomarker, whereas miR-148a represented the only independently significant miRNA. These findings highlight the importance of validating apparent survival associations using multivariable statistical models, since many biomarkers identified by univariate analyses may reflect indirect associations with other clinical or molecular variables. Importantly, age remained the strongest clinical predictor of survival, consistent with previous studies and supporting the robustness of our analytical approach (Louis et al. 2021).

PIK3R1 encodes the p85α regulatory subunit of class IA PI3K and plays a central role in modulating PI3K/AKT signaling (Wen et al. 2012). Although most studies in GBM have focused on alterations affecting PTEN or the catalytic PI3K subunits, accumulating evidence indicates that PIK3R1 itself contributes to GBM biology through genetic alterations and prognostically relevant expression patterns (Mizoguchi et al. 2004; Li et al. 2019). PIK3R1 expression has previously been incorporated into a multivariable gene-expression score associated with clinical outcome in GBM, supporting its potential prognostic relevance at the transcriptional level (Li et al. 2019). In contrast, specific PIK3R1 genetic alterations have been associated with unfavorable outcomes, including PIK3R1 mutations in mesenchymal GBM and the germline PIK3R1 Met326Ile variant (Otani et al. 2017; Park et al. 2019). In the present study, however, higher PIK3R1 expression was independently associated with improved OS, suggesting that the prognostic implications of PIK3R1 may differ according to the molecular feature evaluated, whether gene expression or genetic alteration.

Our findings corroborate the study by Kim et al., who identified miR-148a as a prognostic oncomiR in GBM and demonstrated that its overexpression was associated with shorter OS and enhanced tumor growth, invasion, and stemness through the repression of MIG6 and BIM, leading to increased EGFR signaling (Kim et al. 2014). Consistent with these observations, miR-148a remained an independent predictor of poorer OS in our multivariable Cox model (HR = 1.50, 95% CI 1.09–2.07). Interestingly, Schneider et al. reported increased expression of miR-148a-3p in long-term survivors with GBM, suggesting a seemingly opposite association with prognosis (Schneider et al. 2022). This discrepancy may reflect important differences in patient cohorts, sample size, analytical platforms, and particularly the evaluation of the mature miR-148a-3p isoform rather than total miR-148a expression. Together, these findings suggest that the prognostic significance of miR-148a may be context-dependent and warrants further investigation in larger, molecularly stratified cohorts.

One of the most clinically relevant observations of our study was the excellent discriminatory performance demonstrated by several biomarkers for identification of the mesenchymal subtype. C5AR1, NPC2, PIK3CG, PIK3CD, CXCR4, and IGF1 all exhibited good to excellent AUC values, while miR-22, miR-142-3p, and miR-340 represented the most informative regulatory miRNAs. Notably, the miRNAs composing the mesenchymal classifier also exhibited subtype-specific associations with OS in the proneural subtype, further supporting their biological relevance while highlighting the context-dependent nature of their prognostic effects in GBM. These three miRNAs (miR-22, miR-142-3p, and miR-340) converge on inflammatory and EMT-related programs characteristic of the mesenchymal phenotype, and are discussed individually below.

Although previous studies have demonstrated that the MIR22HG/miR-22 axis promotes GBM progression through enhanced proliferation, invasion, stemness, and activation of Wnt/β-catenin signaling (Han et al. 2020), its association with molecular subtype classification has remained largely unexplored. Consistent with this concept, miR-22 exhibited excellent discriminatory performance for identifying the mesenchymal subtype in our cohort, suggesting that, beyond its established oncogenic functions, it may represent a novel biomarker for molecular subtype stratification in GBM.

Previous studies have demonstrated that miR-142-3p regulates multiple pathways involved in GBM biology, including MGMT-mediated chemoresistance, HMGB1/Wnt/β-catenin signaling, macrophage polarization, and immune escape. Experimental studies have further shown that restoration of miR-142-3p expression suppresses GBM growth and enhances sensitivity to temozolomide, supporting a context-dependent tumor-suppressive role in GBM (Xu et al. 2014; Lee et al. 2018; Wei et al. 2025). However, its association with GBM molecular subtypes has remained largely unexplored. In the present study, miR-142-3p exhibited excellent discriminatory performance for identifying the mesenchymal subtype, suggesting a previously unrecognized role in molecular subtype stratification. Given the close relationship between the mesenchymal subtype and immune remodeling (Wang et al. 2017; Hara et al. 2021), our findings also raise the possibility that miR-142-3p contributes to the molecular programs underlying this phenotype, although functional studies are required to clarify this hypothesis.

In addition, our findings are consistent with previous evidence demonstrating that miR-340 is closely associated with the molecular identity of GBM. Lin et al. showed that miR-340 expression is significantly higher in the proneural subtype and markedly reduced in mesenchymal tumors, while low miR-340 expression was associated with enrichment of epithelial-to-mesenchymal transition (EMT)-related pathways, poorer survival, and increased tumor aggressiveness. Functional analyses further demonstrated that miR-340 suppresses mesenchymal transition by targeting c-MET and downregulating EMT regulators, including ZEB1, Snail, and Slug (Lin et al. 2020). These findings support our observation that reduced miR-340 expression accurately discriminates the mesenchymal subtype, consistent with its significantly lower expression in mesenchymal tumors compared with the other GBM subtypes. This pattern agrees with previous evidence linking miR-340 downregulation to mesenchymal differentiation and further reinforces its potential as a biomarker for molecular subtype classification in GBM.

Importantly, exploratory logistic regression analyses demonstrated that combinations of biomarkers consistently outperformed individual molecules, again reinforcing the concept that GBM subtypes are defined by coordinated molecular programs rather than isolated genetic alterations (Neftel et al. 2019). Because these models were developed and tested within the same cohort, they require future validation in independent patient populations before potential clinical application (Steyerberg and Harrell 2016). Interestingly, although the integrated models showed numerically higher discriminatory performance, pairwise comparisons revealed no statistically significant differences among the evaluated signatures after correction for multiple testing. This finding highlights the three-gene signature comprising C5AR1, CXCR4, and NPC2 as the most parsimonious model, since excellent and internally stable discriminatory performance was achieved without the additional miRNA biomarkers. From a translational perspective, reducing the number of molecular targets may simplify laboratory implementation, decrease assay complexity and costs, and improve reproducibility. Nevertheless, the consistent numerical improvement observed after miRNA incorporation suggests a potential complementary contribution of post-transcriptional information that warrants further investigation and validation in independent cohorts.

One of the major limitations of prediction models developed from public datasets is the potential for overfitting, particularly when model development and performance assessment are conducted within the same cohort (Moons et al. 2019). To address this limitation, we performed comprehensive internal validation using complementary resampling strategies. Bootstrap analysis demonstrated only minimal optimism across all evaluated signatures, indicating that the apparent classification performance was only slightly overestimated. Similarly, repeated stratified cross-validation produced highly consistent discrimination estimates, supporting the robustness of the proposed models.

However, the present study still has limitations. All analyses were based on publicly available transcriptomic datasets, and external validation cohorts in public datasets were not available for confirmation of the proposed molecular signatures. In addition, transcriptomic analyses cannot directly establish causal biological relationships, requiring future functional studies. Finally, the molecular signatures identified here were not evaluated prospectively and therefore should not be interpreted as clinically validated molecular classifier models. Nevertheless, the integration of transcriptomic profiling, co-expression analyses, survival analyses, ROC analyses, and multivariable modeling provides a comprehensive systems-level characterization of the CXCL12/CXCR4 signaling network and identifies several promising candidates for future biological and translational studies.

In conclusion, our findings indicate that the CXCL12/CXCR4 signaling network represents a coordinated transcriptional program strongly associated with the mesenchymal GBM subtype. A parsimonious three-biomarker signature (C5AR1, CXCR4, and NPC2) discriminated mesenchymal tumors with excellent, internally validated accuracy, while PIK3R1 and miR-148a showed independent prognostic relevance. Importantly, the C5AR1/CXCR4/NPC2 signature provided a parsimonious molecular classifier, while integrated gene–miRNA signatures showed additional discriminatory potential. These findings expand the molecular landscape of CXCL12/CXCR4 signaling in GBM and provide a parsimonious, internally validated candidate classifier as a foundation for external and functional validation toward precision molecular stratification.

## Acknowledgements

The authors gratefully acknowledge all researchers, clinicians, patients, and institutions who contributed to the generation, curation, and public sharing of the datasets used in this study, including the Glioma BioDiscovery Portal, cBioPortal and The Cancer Genome Atlas (TCGA). Their commitment to open scientific data has made studies such as ours possible.

## Authors’ contributions

V.P.F. conceived, designed, and supervised the study. T.L.G. and V.P.F. screened the analyses and took responsibility for the integrity of the data and the accuracy of the data analysis, performed the bioinformatics analyses, and wrote and edited the manuscript. G.C.M. performed the bioinformatics analyses, prepared and edited figures, and reviewed and edited the manuscript.

## Funding

This work was funded by Coordenação de Aperfeiçoamento de Pessoal de Nível Superior (CAPES), Conselho Nacional de Desenvolvimento Científico e Tecnológico (CNPq) and Fundação de Amparo à Pesquisa do Estado do Rio de Janeiro (FAPERJ).

## Data availability

The datasets analyzed in this study are publicly available through the Glioma BioDiscovery Portal, cBioPortal, and The Cancer Genome Atlas. Data generated from the analyses are provided within the article and its Supplementary Material.

## Declarations

### Ethics Approval

This study was based exclusively on publicly available, de-identified transcriptomic and clinical data retrieved from the Glioma BioDiscovery Portal, cBioPortal, and The Cancer Genome Atlas (TCGA). No new human or animal data were generated, and no direct interaction with human participants occurred. Therefore, this study did not require approval from an institutional ethics committee.

### Consent to Participate

Not applicable. This study did not involve direct recruitment of human participants; all data were obtained from publicly available, de-identified repositories that had already secured the appropriate informed consent at the time of original data collection.

### Consent for Publication

Not applicable.

### Declaration of Competing Interest

The authors declare no potential conflicts of interest.

## Abbreviations

ACKR3: atypical chemokine receptor 3
AIC: Akaike information criterion
AKT1: AKT serine/threonine kinase 1
ANOVA: analysis of variance
ARHGAP24: Rho GTPase activating protein 24
AUC: area under the receiver operating characteristic curve
C5AR1: complement C5a receptor 1
CI: confidence interval
CNS: central nervous system
CV: cross-validated
CXCL12: C-X-C motif chemokine ligand 12
CXCR4: C-X-C motif chemokine receptor 4
CXCR7: C-X-C motif chemokine receptor 7
EGFR: epidermal growth factor receptor
EMT: epithelial-to-mesenchymal transition
FDR: false discovery rate
GBM: glioblastoma
GPR176: G protein-coupled receptor 176
HR: hazard ratio
IDH: isocitrate dehydrogenase
IDH1: isocitrate dehydrogenase 1
IGF1: insulin-like growth factor 1
JAK/STAT: Janus kinase/signal transducer and activator of transcription
MAPK/ERK: mitogen-activated protein kinase/extracellular signal-regulated kinase
miRNA: microRNA
mRNA: messenger RNA
NF-κB: nuclear factor kappa B; NF1, neurofibromin 1
NPC2: NPC intracellular cholesterol transporter 2
OS: overall survival
PDGFRA: platelet-derived growth factor receptor alpha
PI3K: phosphoinositide 3-kinase
PIK3CA: phosphatidylinositol-4,5-bisphosphate 3-kinase catalytic subunit alpha
PIK3CB: phosphatidylinositol-4,5-bisphosphate 3-kinase catalytic subunit beta
PIK3CD: phosphatidylinositol-4,5-bisphosphate 3-kinase catalytic subunit delta
PIK3CG: phosphatidylinositol-4,5-bisphosphate 3-kinase catalytic subunit gamma
PIK3R1: phosphoinositide-3-kinase regulatory subunit 1
Q1: first quartile
Q3: third quartile
ROC: receiver operating characteristic
ROR2: receptor tyrosine kinase-like orphan receptor 2
TCGA: The Cancer Genome Atlas
TERT: telomerase reverse transcriptase
WHO: World Health Organization
C: classical
M: mesenchymal
N: neural
P: proneural.

## Notes

### Competing Interest Statement

The authors have declared no competing interest.

